# Effectiveness of the adjuvanted RSVPreF3 vaccine in preventing RSV-associated hospitalizations among adults age 60 years or older during two consecutive seasons, United States 2023-2025

**DOI:** 10.64898/2026.12.29.26370978

**Authors:** Carlos G. Grijalva, Yuwei Zhu, Wesley H. Self

## Abstract

**Background:** A single dose of a respiratory syncytial virus (RSV) vaccine is recommended for adults age 60 years or older in the United States. Clarifying the duration of protection derived from initial RSV vaccination is necessary to inform potential revaccination programs. We assessed the adjuvanted RSVPreF3 vaccine effectiveness (VE) against RSV-associated hospitalization among adults aged 60 years or older during two consecutive seasons, considering relevant high-risk subgroups and effectiveness over time.

**Methods:** Retrospective test-negative study using data collected through prospective multicenter hospital-based surveillance of adult hospitalizations in the United States (2023-2025). History of adjuvanted RSVPreF3 vaccination was compared between patients hospitalized with acute respiratory illness who tested positive for RSV (cases) and those who tested negative (controls). VE (%) was calculated as (1-adjusted odds ratio)*100 using multivariable logistic regression models accounting for relevant covariates. VE assessed protection over one season, over two consecutive seasons and during a second season after vaccination.

**Results:** There were 777 RSV cases and 5561 controls in the assessment of VE over one season. Adjuvanted RSVPreF3 VE against RSV-associated hospitalization during a single season was 79.5% (95% CI 55.6, 90.5). VE over two seasons was 63.3% (43.0, 76.4) and VE during a second season after vaccination was 50.4% (23.2, 68.0). VE estimates for subgroups, including by age group and comorbidities, were generally consistent with their VE estimates, but some subgroup estimates had limited precision.

**Conclusion:** The adjuvanted RSVPreF3 vaccine prevented RSV-associated hospitalizations among adults age 60 years or older over one season, two consecutive seasons and during a second season after vaccination.

## BACKGROUND

In the United States, respiratory syncytial virus (RSV) causes seasonal epidemics, typically during the winter months.[1, 2] RSV is an important cause of severe acute respiratory illness (ARI) in older adults, including exacerbations of chronic cardiopulmonary conditions.[1, 3–6] It is estimated that every year, approximately 100,000–150,000 RSV-associated hospitalizations and 4,000–8,000 deaths occur among adults age 60 years or older, in the United States (US).[1, 7]

In June 2023, the Centers for Disease Control and Prevention (CDC) recommended a single dose of an RSV vaccine, including a novel adjuvanted RSVPreF3 vaccine, for prevention of RSV-associated, lower respiratory tract disease among adults age 60 years or older using shared clinical decision-making.[8] In June 2024, the single dose RSV vaccine recommendation was updated as a universal recommendation for all adults age 75 years or older and a risk-based recommendation for adults age 60–74 years who are at increased risk for severe RSV disease and complications.[9, 10]

Early observational studies have demonstrated the effectiveness of a single RSV vaccine dose in preventing hospitalizations for RSV and related complications among adults in a single season.[11–17] Furthermore, extended follow-up of a pivotal prelicensure clinical trial of the adjuvanted RSVPreF3 vaccine has documented sustained protection against RSV lower respiratory tract disease (LRTD) over 2 and 3 seasons.[18] Some observational studies have also reported detectable effectiveness of RSV vaccines during 2 seasons, and a recent report from a healthcare system described effectiveness through a third season.[18–25] However, prelicensure randomized RSV vaccine trials were not designed or powered to estimate efficacy against RSV-associated hospitalization; and those experimental studies underrepresented or excluded relevant vulnerable groups including adults age 80 years or older and those with chronic and unstable medical conditions, and those with immunocompromising conditions. Moreover, multicenter vaccine effectiveness studies would be helpful to complement findings from single healthcare system studies. Comprehensive studies examining the durability of the protection of the initial RSV vaccination among older adults, including clinically relevant severe endpoints, and examination of vaccine effectiveness (VE) among groups at high-risk for complications will be informative for ongoing discussions about potential revaccination of older adults with RSV vaccines.

Between 2019 and 2025, the Investigating Respiratory Viruses in the Acutely Ill (IVY) Network examined the effectiveness of vaccines in preventing hospitalizations for acute respiratory infections and their complications among US adults. This large multicenter network prospectively enrolled adults hospitalized with acute respiratory illnesses and applied a test negative/case-control design for VE assessments. The IVY Network continuously and systematically collected detailed information between 2019 and 2025 which enables studies of vaccine effectiveness, including two RSV seasons after the first recommendation of RSV vaccines for US adults. The current study examined the effectiveness of an adjuvanted RSVPreF3 vaccine (Arexvy; GSK) against RSV-associated hospitalization among adults[26] over time and deriving estimates for groups at high-risk for severe disease and complications.

## METHODS

### Data source: the IVY research network

We analyzed data collected by the IVY Network. IVY was a multicenter surveillance platform that prospectively enrolled adults hospitalized with ARI at 26 hospitals in 20 US states. The IVY network was funded by the Centers for Disease Control and Prevention (CDC) and coordinated by Vanderbilt University Medical Center. This report describes a secondary analysis of previously collected data from the IVY Network and was approved by the IRB of Vanderbilt University Medical Center.

### Study design: Test-negative design

The IVY Network applied a test-negative study design, and its enrollment and data collection processes have been previously described.[4, 11, 27–30] In brief, enrollment teams attempted to enroll all adults hospitalized for acute respiratory illness (ARI) who had laboratory-confirmed RSV, SARS-CoV-2 or influenza based on clinical viral testing conducted at each enrolling hospital. For each enrolled patient with confirmed RSV, SARS-CoV-2 or influenza, enrollment teams also enrolled, within two weeks, at least one patient who met syndromic criteria for ARI and tested negative for RSV, SARS-CoV-2 and influenza based on clinical viral testing. In addition to clinical viral testing in the enrolling hospital, nasal swabs were collected from enrolled patients and systematically tested at a central laboratory (Vanderbilt University Medical Center) for RSV, SARS-CoV-2 and influenza by reverse transcription-polymerase chain reaction (RT-PCR) using standardized methods.[26]

### RSV cases and controls

This study was restricted to enrolled adults 60 years or older who were hospitalized with ARI during October 1, 2023–April 30, 2025 and had clinical testing for RSV, SARS-CoV-2 or influenza within 10 days of illness onset and within 3 days of hospital admission. Patients who tested positive for RSV only were considered RSV cases, and patients who tested negative for RSV, SARS-CoV-2 and influenza were considered controls. We excluded controls who tested positive for other viral vaccine preventable diseases (SARS-CoV-2 and influenza) to avoid known issues derived from correlation of preferences for respiratory virus vaccines.[31] Patients who had negative clinical viral testing and subsequently tested positive for RSV on central laboratory testing were considered as RSV cases. Patients who received an RSV vaccine other than the adjuvanted RSVPreF3 vaccine against RSV during the study period were excluded from this analysis. The study period started on October 1^st^ 2023 and continued through April 30^th^ 2025 and encompassed two consecutive RSV seasons: 2023-2024 (from October 1, 2023 through March 31, 2024) and 2024-2025 (from October 1, 2024 through April 30, 2025). Duration of seasons was in part informed by viral activity surveillance, and some assessments also included the period in between seasons (Figure 1).

**Figure 1.**
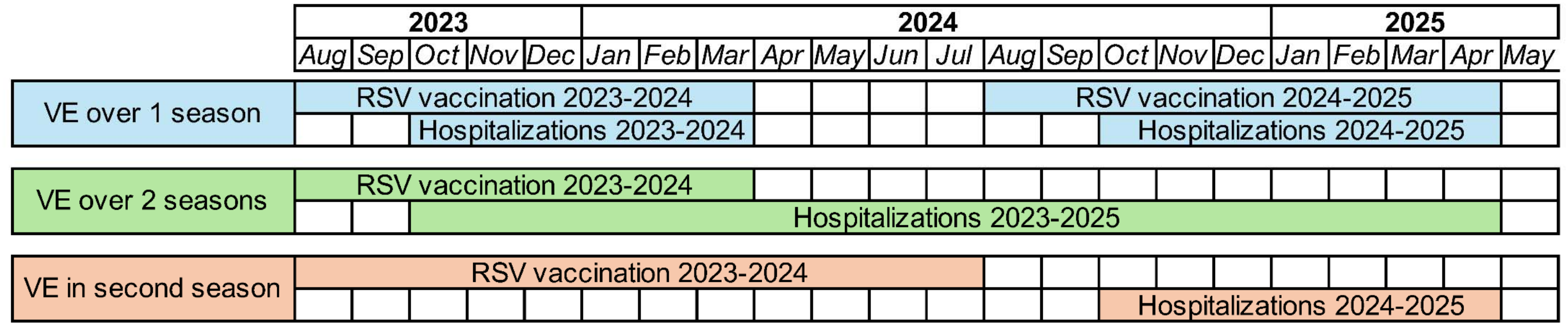
Assessments of adjuvanted RSVPreF3 vaccine effectiveness (VE) over time.

### Data collection and study covariates

For each enrolled patient, detailed sociodemographic and clinical data were obtained from in-depth electronic medical record (EMR) review and standardized patient interviews conducted by trained surveillance personnel. Race and ethnicity were self-reported and collected because of their potential association with RSV vaccination and RSV-associated hospitalization. Socioeconomic status was indirectly assessed using the social vulnerability index (SVI), a CDC derived measurement of community level risk of adverse outcomes during disasters based on the area of residence.[32] Region of hospitalization was classified according to the United States Department of Health and Human Services (HHS) regions.[33, 34] Residence in a long-term facility was defined as living in a nursing home, assisted living, rehabilitation hospital, or other subacute or chronic facility at time of hospitalization. Healthcare utilization history assessed outpatient visits and hospital admissions in the year prior to hospitalization.

Data on comorbidities present at time of hospitalization included cardiovascular disease (excluding hypertension), neurologic disease, pulmonary disease, gastrointestinal disease, endocrine disease, kidney disease, and hematologic disease.

Immunocompromising conditions refer to comorbidities associated with moderate to severe immunosuppression including newly diagnosed solid tumor or hematologic malignancy or treatment for a malignancy within the previous 6 months, solid organ transplant, hematopoietic cell transplant, HIV infection/AIDS, primary immunodeficiency, use of immunosuppressive medication in the past 30 days, or other conditions that cause moderate to severe immunosuppression.[35, 36] Additional information about study comorbidities, including immunocompromising conditions is presented in Supplemental Table 1.

### Classification of RSV vaccination status

RSV vaccination history was gathered systematically for all enrolled patients, regardless of viral testing or viral detections. RSV vaccination information was verified through review of EMR data, state or city vaccine registries, and plausible self-report using a hierarchical approach.[26] This study examined the effectiveness of vaccination with an adjuvanted RSVPreF3 vaccine, and vaccination history was ascertained starting when the first RSV vaccines became available for use to capture the entire patient’s RSV vaccination history, including vaccination that may have occurred in the previous season. We classified adjuvanted RSVPreF3 vaccination status among hospitalized patients as follows: 1) unvaccinated, defined as no prior receipt of adjuvanted RSVPreF3 vaccine (or any other RSV vaccine) at any time prior to enrollment; and 2) vaccinated, defined as receipt of a single dose of adjuvanted RSVPreF3 vaccine 14 or more days before illness onset. Patients who received more than one adjuvanted RSVPreF3 vaccine dose or received adjuvanted RSVPreF3 vaccine less than 14 days before illness onset were excluded.

### Assessment of RSV vaccination effectiveness over time

Adjuvanted RSVPreF3 vaccine effectiveness (VE) was assessed over one season, over two consecutive seasons and during a second season after vaccination (Figure 1). The assessment of VE over one season included patients hospitalized from October 1, 2023 through March 31, 2024 and ascertained adjuvanted RSVPreF3 vaccination from August 1, 2023 through March 31, 2024, and patients hospitalized from October 1, 2024 through April 30, 2025 and ascertained adjuvanted RSVPreF3 vaccination from August 1, 2024 through April 30, 2025.

To complement previous reports,[26] we conducted an assessment of the effectiveness of the adjuvanted RSVPreF3 vaccine over 2 consecutive RSV seasons which included patients hospitalized from October 1, 2023 through April 30, 2025, and ascertained their adjuvanted RSVPreF3 vaccination from August 1, 2023 through March 31, 2024. A separate assessment of vaccine effectiveness during a second season after vaccination included patients hospitalized from October 1, 2024 through April 30, 2025 and ascertained their adjuvanted RSVPreF3 vaccination from August 1, 2023 through July 31, 2024 (Figure 1).

### Statistical analysis

We used descriptive statistics to characterize RSV cases and controls by vaccination status. We estimated the effectiveness of the adjuvanted RSVPreF3 vaccine against RSV-associated hospitalization, based on patients included in each time window of vaccination assessment. Multivariable logistic regression models with clustering by enrollment site were used to compare the odds of adjuvanted RSVPreF3 vaccination between RSV cases and controls. Odds ratios were computed adjusting for covariates selected *a priori*, including admission month, health and human services (HHS) region, race, sex, age, immunocompromised status, number of comorbidities (excluding immunocompromising conditions), and healthcare utilization during the year prior to hospitalization. VE (%) was calculated as (1 – adjusted odds ratio) x 100%.

Planned subgroup analyses for VE assessments included: (1) by age groups (strata: 60–74 years or 75 years or older); (2) by number of non-immunosuppressive chronic comorbidities (strata: one or more, two or more); and (3) by presence of a moderate-to-severe immunocompromising condition (strata: immunocompetent or immunocompromised). In addition to age groups, we also examined subgroups by other variables that may serve as surrogate indicators for frailty, including residence in long-term care facilities, and healthcare use during the year prior to hospitalization.

To assess the robustness of our findings, we estimated the strength of a potential unmeasured or partially accounted for confounding factor(s) using E-values for the main estimates and for the lower limit of the 95% confidence interval.[37, 38] Analyses were conducted in R (version 4.6.0) and Stata SE (version 19.5).

## RESULTS

### Study populations and assessments of vaccination over time

For the assessment of VE over one season, there were 777 RSV cases and 5561 controls, including 253 vaccinated and 6085 unvaccinated patients. The median age of cases and controls was 73.7 and 73.1 years, respectively. The prevalence of at least 1 comorbidity was 87.3% among cases and 85.8% among controls, whereas the corresponding prevalence of moderate or severe immunocompromising conditions was 22.9% and 25.5% (Table 1).

**Table 1.** Characteristics of cases and controls by vaccination status for assessment of vaccine effectiveness over one season.

|  | **Control** |  | **Case** |  |
|  | **Unvaccinated<br>(N=5315)** | **Vaccinated<br>(N=246)** | **Unvaccinated<br>(N=770)** | **Vaccinated<br>(N=7)** |
|---|---|---|---|---|
| **Age, years** |  |  |  |  |
| Median [Min, Max] | 72.0 [60.0, 104] | 76.0 [60.0, 98.0] | 72.0 [60.0, 103] | 74.0 [63.0, 83.0] |
| 60-74 years | 3215 (60.5%) | 109 (44.3%) | 447 (58.1%) | 5 (71.4%) |
| 75 or more years | 2100 (39.5%) | 137 (55.7%) | 323 (41.9%) | 2 (28.6%) |
| **Sex** |  |  |  |  |
| Female | 2693 (50.7%) | 117 (47.6%) | 409 (53.1%) | 3 (42.9%) |
| Male | 2622 (49.3%) | 129 (52.4%) | 361 (46.9%) | 4 (57.1%) |
| **Race and ethnicity** |  |  |  |  |
| Non-Hispanic white | 3143 (59.1%) | 203 (82.5%) | 416 (54.0%) | 3 (42.9%) |
| Non-Hispanic black | 1208 (22.7%) | 20 (8.1%) | 181 (23.5%) | 2 (28.6%) |
| Hispanic | 615 (11.6%) | 17 (6.9%) | 114 (14.8%) | 2 (28.6%) |
| Other | 241 (4.5%) | 5 (2.0%) | 40 (5.2%) | 0 (0%) |
| Unknown | 108 (2.0%) | 1 (0.4%) | 19 (2.5%) | 0 (0%) |
| **Social Vulnerability Index** |  |  |  |  |
| Low | 1743 (32.8%) | 123 (50.0%) | 221 (28.7%) | 3 (42.9%) |
| Moderate | 873 (16.4%) | 49 (19.9%) | 130 (16.9%) | 0 (0%) |
| High | 2472 (46.5%) | 65 (26.4%) | 381 (49.5%) | 4 (57.1%) |
| Unknown | 227 (4.3%) | 9 (3.7%) | 38 (4.9%) | 0 (0%) |
| **HHS Region** |  |  |  |  |
| 1 | 1140 (21.4%) | 66 (26.8%) | 181 (23.5%) | 1 (14.3%) |
| 2 | 458 (8.6%) | 1 (0.4%) | 62 (8.1%) | 0 (0%) |
| 3 | 48 (0.9%) | 2 (0.8%) | 9 (1.2%) | 0 (0%) |
| 4 | 783 (14.7%) | 32 (13.0%) | 132 (17.1%) | 3 (42.9%) |
| 5 | 746 (14.0%) | 33 (13.4%) | 105 (13.6%) | 1 (14.3%) |
| 6 | 563 (10.6%) | 20 (8.1%) | 68 (8.8%) | 0 (0%) |
| 7 | 226 (4.3%) | 3 (1.2%) | 26 (3.4%) | 0 (0%) |
| 8 | 717 (13.5%) | 50 (20.3%) | 104 (13.5%) | 0 (0%) |
| 9 | 470 (8.8%) | 29 (11.8%) | 52 (6.8%) | 2 (28.6%) |
| 10 | 164 (3.1%) | 10 (4.1%) | 31 (4.0%) | 0 (0%) |
| **Healthcare utilization and long-term care residence** |  |  |  |  |
| Resident of a long-term care facility | 470 (8.8%) | 13 (5.3%) | 54 (7.0%) | 1 (14.3%) |
| Any outpatient visits in last year | 4759 (89.5%) | 238 (96.7%) | 684 (88.8%) | 6 (85.7%) |
| Any previous hospitalizations in last year | 3467 (65.2%) | 139 (56.5%) | 460 (59.7%) | 6 (85.7%) |
| **Comorbidities** |  |  |  |  |
| Cardiovascular disease* | 2873 (54.1%) | 128 (52.0%) | 382 (49.6%) | 4 (57.1%) |
| Chronic lung disease | 2494 (46.9%) | 113 (45.9%) | 375 (48.7%) | 3 (42.9%) |
| Neurologic disease | 1119 (21.1%) | 36 (14.6%) | 176 (22.9%) | 2 (28.6%) |
| Gastrointestinal disease | 473 (8.9%) | 19 (7.7%) | 61 (7.9%) | 0 (0%) |
| Endocrine disease | 2467 (46.4%) | 113 (45.9%) | 349 (45.3%) | 5 (71.4%) |
| Renal disease | 1501 (28.2%) | 60 (24.4%) | 214 (27.8%) | 2 (28.6%) |
| Hematologic disease | 1070 (20.1%) | 46 (18.7%) | 127 (16.5%) | 2 (28.6%) |
| **Comorbidity groups (excluding immunocompromising conditions)** |  |  |  |  |
| 1 or more | 4560 (85.8%) | 214 (87.0%) | 671 (87.1%) | 7 (100%) |
| 2 or more | 2836 (53.4%) | 116 (47.2%) | 392 (50.9%) | 4 (57.1%) |
| **Moderate or severe immunocompromising conditions** | 1355 (25.5%) | 65 (26.4%) | 174 (22.6%) | 4 (57.1%) |
| Malignancy | 567 (10.7%) | 24 (9.8%) | 67 (8.7%) | 4 (57.1%) |
| Solid organ transplant | 190 (3.6%) | 14 (5.7%) | 31 (4.0%) | 0 (0%) |
| Hematopoietic stem cell transplant | 50 (0.9%) | 2 (0.8%) | 24 (3.1%) | 0 (0%) |
| HIV/AIDS | 34 (0.6%) | 1 (0.4%) | 5 (0.6%) | 1 (14.3%) |
| Immunotherapy | 237 (4.5%) | 10 (4.1%) | 32 (4.2%) | 0 (0%) |
| Congenital immunodeficiency syndrome | 2 (0.0%) | 0 (0%) | 0 (0%) | 0 (0%) |
| Other condition with moderate/severe immunosuppression | 65 (1.2%) | 5 (2.0%) | 10 (1.3%) | 0 (0%) |
| **Days since RSV vaccination to onset, median [min, max]** | - | 92.0 [14.0, 224] | - | 72.0 [46.0, 196] |

Footnote: Race and ethnicity were self-reported and collected because of their potential association with RSV vaccination and RSV-associated hospitalization. The SVI (Social Vulnerability Index) is a community-level measure that is derived from 16 US Census variables to provide a composite measure of communities at risk of adverse outcomes during disaster events, in which a higher index score indicates increased risk. Hospitals by US Department of Health and Human Services (HHS) regions included the following region 1: Baystate Medical Center (Springfield, Massachusetts), Beth Israel Deaconess Medical Center (Boston, Massachusetts), and Yale University (New Haven, Connecticut); region 2: Montefiore Medical Center (New York City borough of the Bronx, New York); region 3: Johns Hopkins Hospital (Baltimore, Maryland); region 4: Emory University Medical Center (Atlanta, Georgia), University of Miami Medical Center (Miami, Florida), Vanderbilt University Medical Center (Nashville, Tennessee), and Wake Forest University Baptist Medical Center (Winston-Salem, North Carolina); region 5: Cleveland Clinic (Cleveland, Ohio), Hennepin County Medical Center (Minneapolis, Minnesota), Henry Ford Health (Detroit, Michigan), The Ohio State University Wexner Medical Center (Columbus, Ohio), and University of Michigan Hospital (Ann Arbor, Michigan); region 6: Baylor Scott & White Medical Center (Temple, Texas) and Baylor University Medical Center (Dallas, Texas); region 7: Barnes-Jewish Hospital (St Louis, Missouri) and University of Iowa Hospitals (Iowa City, Iowa); region 8: Intermountain Medical Center (Murray, Utah) and UCHealth, University of Colorado Hospital (Aurora, Colorado); region 9: University of Arizona Medical Center (Phoenix, Arizona) and Stanford University Medical Center (Stanford, California); and region 10: Oregon Health & Science University Hospital (Portland, Oregon) and University of Washington (Seattle, Washington). Long-term care facilities included patients living in nursing homes, assisted living, a rehabilitation hospital, or other subacute or long-term facility. \*Cardiovascular disease did not include arterial hypertension.

The assessment of VE over two consecutive seasons included 825 RSV cases and 8050 controls, including 670 vaccinated and 8205 unvaccinated patients. The median age was 73.7 years for RSV cases and 73.3 years for controls. About 87.5% of cases and 85.4% of controls had at least 1 comorbidity. The corresponding prevalence of moderate or severe immunocompromising conditions was 22.7% and 26.7%. For the assessment of VE during a second season after vaccination, we included 437 RSV cases and 2844 controls, including 300 vaccinated and 2981 unvaccinated patients. The median age of cases and controls was 73.8 and 73.2 years, respectively. The prevalence of at least 1 comorbidity was 86.7% among cases and 86.3% among controls, whereas the corresponding prevalence of moderate or severe immunocompromising conditions was 23.3% and 28.6% (Supplemental Tables 2 and 3).

### VE against RSV-associated hospitalization over time

Among 777 case patients with RSV-associated hospitalizations, there were only 7 (0.9%) who had received adjuvanted RSVPreF3 vaccine, compared with 246/5561 (4.4%) control patients. Adjuvanted RSVPreF3 VE against RSV-associated hospitalization over one season was 79.5% (95% CI 55.6, 90.5). Within subgroups VE was 76.5% (48.4, 89.3) among patients with 1 or more comorbidities, 73.4% (33.3, 89.4) among patients with 2 or more comorbidities, 89.0% (72.3, 95.6) among patients without immunocompromising conditions (immunocompetent) and 50.3% (-17.3, 79.0) among patients with immunocompromising conditions (Figure 2 and Table 2). In examinations of subgroups using healthcare use as a surrogate for frailty, VE was 81.1% (57.9, 91.5) among patients who were not residents of long-term care facilities, 82.1% (59.2, 92.1) among those patients with outpatient visits during the prior year, 94.4% (54.7, 99.3) among patients without hospitalizations during the prior year, and 65.2% (21.7, 84.6) among those with hospitalizations during the prior year (Table 2).

**Figure 2.**
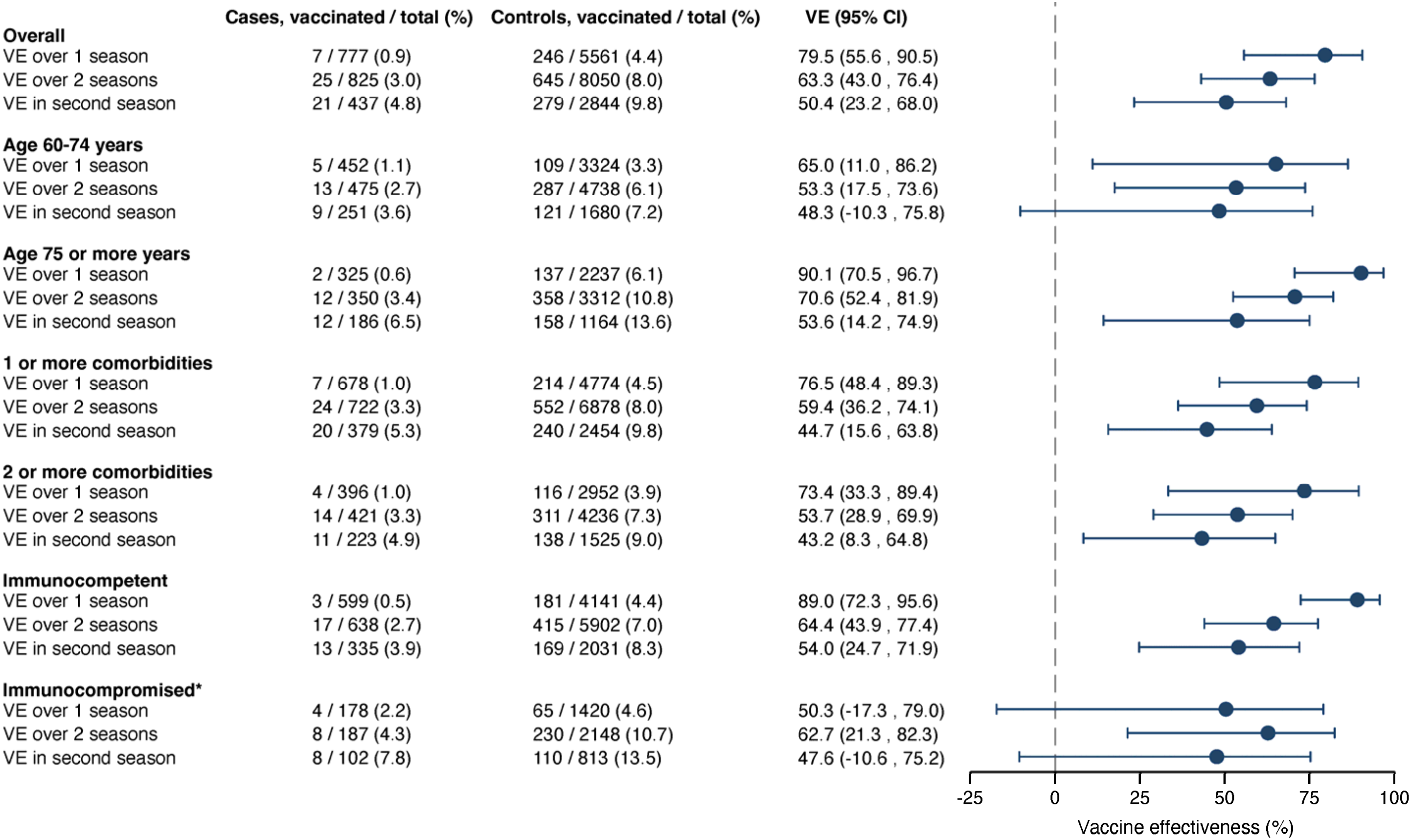
Adjuvanted RSVPreF3 vaccine effectiveness against RSV-associated hospitalization over time including subgroups. Covariates included in the multivariable regression models were admission month, HHS region, race, sex, age, immunocompromised status, comorbidities (excluding immunocompromising conditions, 0-1, 2, 3+), and healthcare utilization history (any outpatient visit or hospital admission in the past year). Comorbidities included cardiovascular disease (excluding hypertension), neurologic disease, pulmonary disease, gastrointestinal disease, endocrine disease, kidney disease, and hematologic disease. *Immunocompromised refers to patients with moderate or severe immunocompromising conditions including newly diagnosed solid tumor or hematologic malignancy or treatment for a malignancy within the previous 6 months, solid organ transplant, hematopoietic cell transplant, HIV infection, primary immunodeficiency, use of immunosuppressive medication in the past 30 days, or other conditions that cause moderate or severe immunosuppression (See Supplemental Table 1 for more details).

**Table 2.**
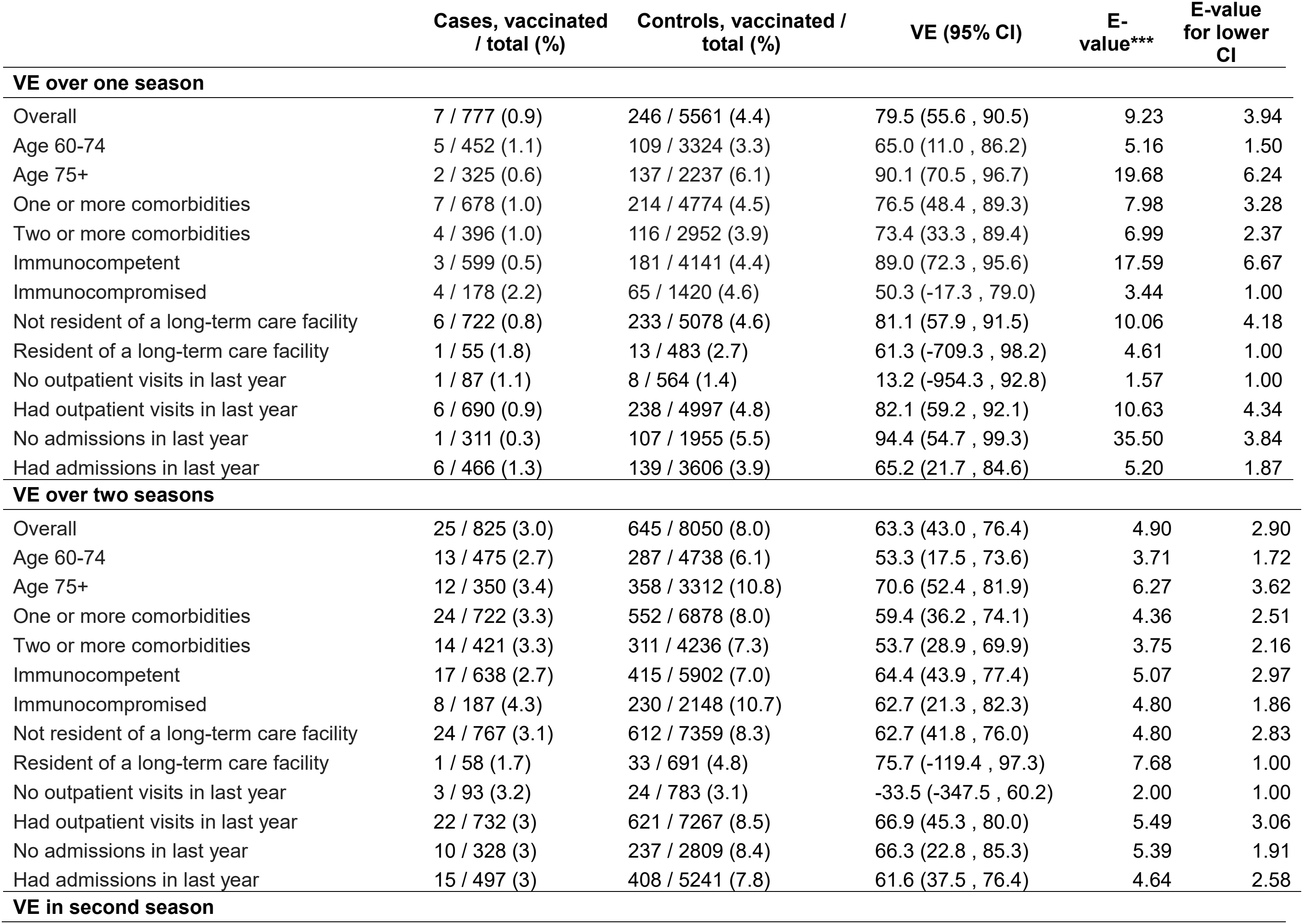
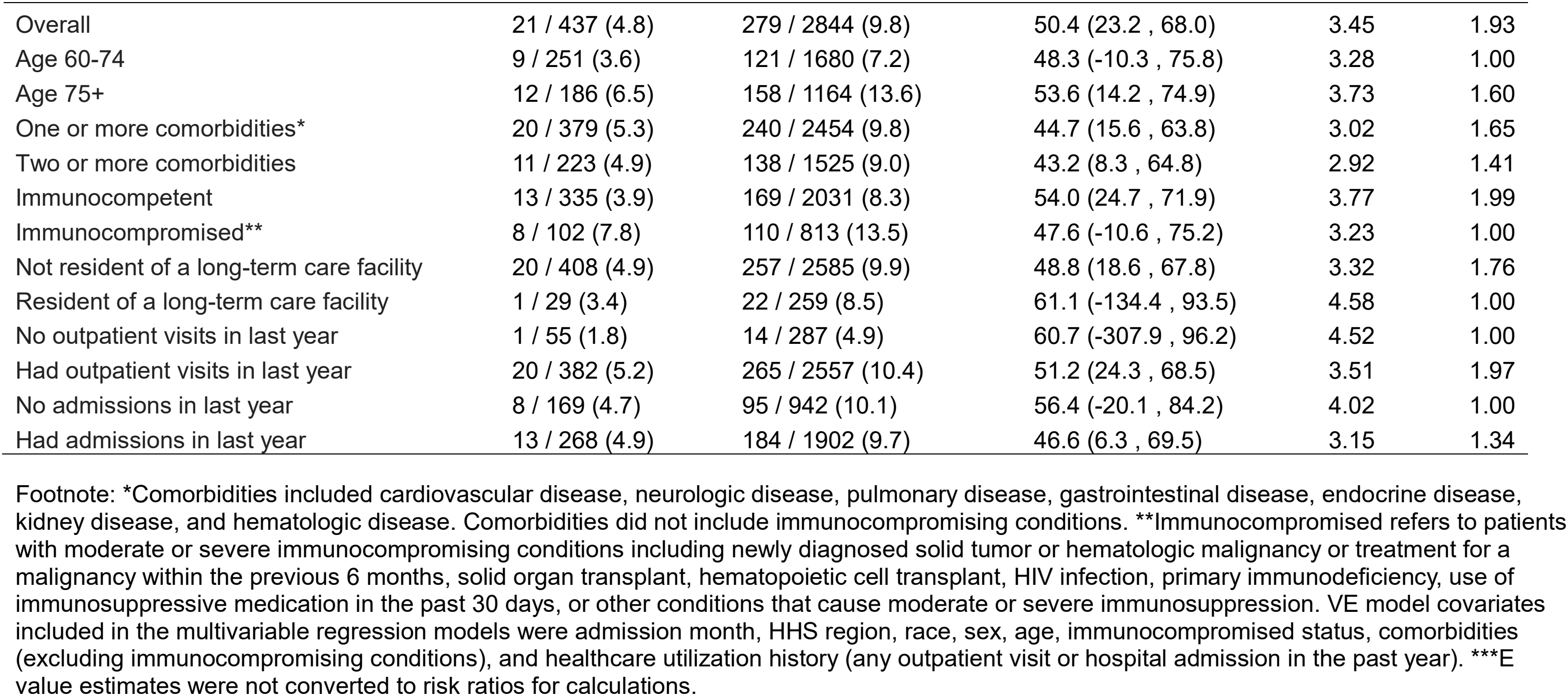
Adjuvanted RSVPreF3 vaccine effectiveness (VE) over time and E-value estimates.

|  | **Cases, vaccinated / total (%)** | **Controls, vaccinated / total (%)** | **VE (95% CI)** | **E-value\*\*\*** | **E-value for lower CI** |
|---|---|---|---|---|---|
| **VE over one season** |  |  |  |  |  |
| Overall | 7 / 777 (0.9) | 246 / 5561 (4.4) | 79.5 (55.6 , 90.5) | 9.23 | 3.94 |
| Age 60-74 | 5 / 452 (1.1) | 109 / 3324 (3.3) | 65.0 (11.0 , 86.2) | 5.16 | 1.50 |
| Age 75+ | 2 / 325 (0.6) | 137 / 2237 (6.1) | 90.1 (70.5 , 96.7) | 19.68 | 6.24 |
| One or more comorbidities | 7 / 678 (1.0) | 214 / 4774 (4.5) | 76.5 (48.4 , 89.3) | 7.98 | 3.28 |
| Two or more comorbidities | 4 / 396 (1.0) | 116 / 2952 (3.9) | 73.4 (33.3 , 89.4) | 6.99 | 2.37 |
| Immunocompetent | 3 / 599 (0.5) | 181 / 4141 (4.4) | 89.0 (72.3 , 95.6) | 17.59 | 6.67 |
| Immunocompromised | 4 / 178 (2.2) | 65 / 1420 (4.6) | 50.3 (-17.3 , 79.0) | 3.44 | 1.00 |
| Not resident of a long-term care facility | 6 / 722 (0.8) | 233 / 5078 (4.6) | 81.1 (57.9 , 91.5) | 10.06 | 4.18 |
| Resident of a long-term care facility | 1 / 55 (1.8) | 13 / 483 (2.7) | 61.3 (-709.3 , 98.2) | 4.61 | 1.00 |
| No outpatient visits in last year | 1 / 87 (1.1) | 8 / 564 (1.4) | 13.2 (-954.3 , 92.8) | 1.57 | 1.00 |
| Had outpatient visits in last year | 6 / 690 (0.9) | 238 / 4997 (4.8) | 82.1 (59.2 , 92.1) | 10.63 | 4.34 |
| No admissions in last year | 1 / 311 (0.3) | 107 / 1955 (5.5) | 94.4 (54.7 , 99.3) | 35.50 | 3.84 |
| Had admissions in last year | 6 / 466 (1.3) | 139 / 3606 (3.9) | 65.2 (21.7 , 84.6) | 5.20 | 1.87 |
| **VE over two seasons** |  |  |  |  |  |
| Overall | 25 / 825 (3.0) | 645 / 8050 (8.0) | 63.3 (43.0 , 76.4) | 4.90 | 2.90 |
| Age 60-74 | 13 / 475 (2.7) | 287 / 4738 (6.1) | 53.3 (17.5 , 73.6) | 3.71 | 1.72 |
| Age 75+ | 12 / 350 (3.4) | 358 / 3312 (10.8) | 70.6 (52.4 , 81.9) | 6.27 | 3.62 |
| One or more comorbidities | 24 / 722 (3.3) | 552 / 6878 (8.0) | 59.4 (36.2 , 74.1) | 4.36 | 2.51 |
| Two or more comorbidities | 14 / 421 (3.3) | 311 / 4236 (7.3) | 53.7 (28.9 , 69.9) | 3.75 | 2.16 |
| Immunocompetent | 17 / 638 (2.7) | 415 / 5902 (7.0) | 64.4 (43.9 , 77.4) | 5.07 | 2.97 |
| Immunocompromised | 8 / 187 (4.3) | 230 / 2148 (10.7) | 62.7 (21.3 , 82.3) | 4.80 | 1.86 |
| Not resident of a long-term care facility | 24 / 767 (3.1) | 612 / 7359 (8.3) | 62.7 (41.8 , 76.0) | 4.80 | 2.83 |
| Resident of a long-term care facility | 1 / 58 (1.7) | 33 / 691 (4.8) | 75.7 (-119.4 , 97.3) | 7.68 | 1.00 |
| No outpatient visits in last year | 3 / 93 (3.2) | 24 / 783 (3.1) | -33.5 (-347.5 , 60.2) | 2.00 | 1.00 |
| Had outpatient visits in last year | 22 / 732 (3) | 621 / 7267 (8.5) | 66.9 (45.3 , 80.0) | 5.49 | 3.06 |
| No admissions in last year | 10 / 328 (3) | 237 / 2809 (8.4) | 66.3 (22.8 , 85.3) | 5.39 | 1.91 |
| Had admissions in last year | 15 / 497 (3) | 408 / 5241 (7.8) | 61.6 (37.5 , 76.4) | 4.64 | 2.58 |
| **VE in second season** |  |  |  |  |  |
| Overall | 21 / 437 (4.8) | 279 / 2844 (9.8) | 50.4 (23.2 , 68.0) | 3.45 | 1.93 |
| Age 60-74 | 9 / 251 (3.6) | 121 / 1680 (7.2) | 48.3 (-10.3 , 75.8) | 3.28 | 1.00 |
| Age 75+ | 12 / 186 (6.5) | 158 / 1164 (13.6) | 53.6 (14.2 , 74.9) | 3.73 | 1.60 |
| One or more comorbidities* | 20 / 379 (5.3) | 240 / 2454 (9.8) | 44.7 (15.6 , 63.8) | 3.02 | 1.65 |
| Two or more comorbidities | 11 / 223 (4.9) | 138 / 1525 (9.0) | 43.2 (8.3 , 64.8) | 2.92 | 1.41 |
| Immunocompetent | 13 / 335 (3.9) | 169 / 2031 (8.3) | 54.0 (24.7 , 71.9) | 3.77 | 1.99 |
| Immunocompromised** | 8 / 102 (7.8) | 110 / 813 (13.5) | 47.6 (-10.6 , 75.2) | 3.23 | 1.00 |
| Not resident of a long-term care facility | 20 / 408 (4.9) | 257 / 2585 (9.9) | 48.8 (18.6 , 67.8) | 3.32 | 1.76 |
| Resident of a long-term care facility | 1 / 29 (3.4) | 22 / 259 (8.5) | 61.1 (-134.4 , 93.5) | 4.58 | 1.00 |
| No outpatient visits in last year | 1 / 55 (1.8) | 14 / 287 (4.9) | 60.7 (-307.9 , 96.2) | 4.52 | 1.00 |
| Had outpatient visits in last year | 20 / 382 (5.2) | 265 / 2557 (10.4) | 51.2 (24.3 , 68.5) | 3.51 | 1.97 |
| No admissions in last year | 8 / 169 (4.7) | 95 / 942 (10.1) | 56.4 (-20.1 , 84.2) | 4.02 | 1.00 |
| Had admissions in last year | 13 / 268 (4.9) | 184 / 1902 (9.7) | 46.6 (6.3 , 69.5) | 3.15 | 1.34 |

Footnote: \*Comorbidities included cardiovascular disease, neurologic disease, pulmonary disease, gastrointestinal disease, endocrine disease, kidney disease, and hematologic disease. Comorbidities did not include immunocompromising conditions. \*\*Immunocompromised refers to patients with moderate or severe immunocompromising conditions including newly diagnosed solid tumor or hematologic malignancy or treatment for a malignancy within the previous 6 months, solid organ transplant, hematopoietic cell transplant, HIV infection, primary immunodeficiency, use of immunosuppressive medication in the past 30 days, or other conditions that cause moderate or severe immunosuppression. VE model covariates included in the multivariable regression models were admission month, HHS region, race, sex, age, immunocompromised status, comorbidities (excluding immunocompromising conditions), and healthcare utilization history (any outpatient visit or hospital admission in the past year). \*\*\*E value estimates were not converted to risk ratios for calculations.

Adjuvanted RSVPreF3 VE over two seasons was 63.3% (43.0, 76.4) and in a second season after vaccination was 50.4% (23.2, 68.0). VE estimates for subgroups, including those based on age groups, comorbidities and history of healthcare use, were generally consistent with their overall VE estimates, but some subgroups had limited precision (Figure 2 and Table 2).

To assess the sensitivity of our estimates to potential unmeasured confounding factors, we estimated E-values for the VE estimate and the corresponding values for the lowest boundary of the corresponding confidence interval. Overall VE estimates had E-values of 3.45 or higher, suggesting that an unmeasured or partially accounted for factor would need a strong association with vaccination and RSV-associated hospitalizations to explain away our observed associations. Similarly, the more conservative E-value for the confidence interval limit closest to the null for the overall VE estimates was 1.93 or higher, indicating that an unmeasured or partially accounted for factor would need a moderate association with vaccination and RSV-hospitalizations to explain away our observed associations (Table 2).

## DISCUSSION

After recommendation of a single dose of RSV vaccines for older adults, studies with long term follow-up are needed to determine the duration of protection derived from RSV vaccines and to inform decisions on potential revaccination. There are few examinations of long-term effectiveness of currently recommended RSV vaccines. In this study, vaccination with adjuvanted RSVPreF3 vaccine was associated with reduced risk of RSV-associated hospitalization, and high and sustained protection was demonstrated over two consecutive seasons. Vaccine effectiveness was shown over one season, two consecutive seasons and during a second season after vaccination. Effectiveness was demonstrated among all adults, and among adults with multiple comorbidities.

Extended follow-up of a multicenter randomized controlled trial of adjuvanted RSVPreF3 vaccine has reported significant protection over three seasons against lower respiratory tract disease among older adults.[18, 39] However, the primary trial endpoint was RSV-lower respiratory tract disease (LRTD), not hospitalization. Effectiveness of RSV vaccines, including the adjuvanted RSVPreF3 vaccine, over two seasons has been also reported among US veterans but vaccine effectiveness studies in the general US adult population remain limited.[25] Additional studies with longer follow-up will be useful to monitor the increasing uptake of RSV vaccines, the overall clinical effectiveness of vaccination, and whether long term effectiveness is consistent across patients with different risk profiles.

Although studies have reported sustained effectiveness of RSV vaccines during a second or third season after vaccination, those studies have also documented reductions in effectiveness after the initial season of vaccination.[22, 23, 25] Our results are consistent with those effectiveness patterns, and provide additional details on the effectiveness of adjuvanted RSVPreF3 vaccine among subgroups of patients at high risk for complications, including those with advanced age and those with multiple comorbidities. Effectiveness over two seasons was demonstrated overall and among patients with non-immunosuppressive comorbidities. Importantly, vaccine effectiveness point estimates for patients with underlying moderate or severe immunosuppression were generally consistent with these observations although the precision of some estimates was limited. These findings are consistent with other recent reports[18, 39] and underscore the need for continuous monitoring of the long-term effectiveness of vaccination and complementary strategies to protect these patients at high-risk for complications.

Findings from this study should be considered in the context of ongoing and evolving efforts to mitigate RSV disease. The study period covered the initial years of use of adjuvanted RSVPreF3 vaccine among US older adults, and vaccination was relatively uncommon, which limited sample size and the stability and precision of some estimates. As RSV vaccination increases in older adults, there is also increasing immunization of pregnant women and young infants with RSV vaccines and monoclonal antibodies, respectively, which is rapidly changing the epidemiology of RSV disease in infants.[40] Furthermore, RSV vaccination is also recommended for adults age 50-59 years old at high-risk for complications.[41] Whether this concurrent RSV immunization of infants and other age groups may have implications for RSV transmission and disease among older age groups remains unclear.[42]

Study findings should be interpreted considering some limitations. Although our analyses accounted for measured confounding factors, we cannot rule out the possibility of residual confounding. We attempted to quantify the strength of unmeasured or imperfectly measured confounding factors that may be needed to explain away our observed associations and reported E-values for the main point estimate and for the lower boundary of our confidence intervals, which suggested that potential unaccounted for factors would need to have at least moderate strength of associations with vaccination and RSV-hospitalizations to nullify our findings. Our assessments of the durability of vaccine effectiveness were planned to complement previous single season assessments and encompassed two consecutive seasons. Additional studies designed to examine the durability of effectiveness during additional seasons would be informative. The study enrollment sites mainly represent major academic medical centers in the United States and findings may not be directly generalizable to other patients from other settings.

In conclusion, vaccination with adjuvanted RSVPreF3 vaccine was associated with sustained reductions in the risk of RSV-associated hospitalization over two consecutive seasons among older adults overall and in patients with multiple comorbidities.

## Data Availability

Study data cannot be made available

## Supplemental Tables

**Supplemental Table 1.**
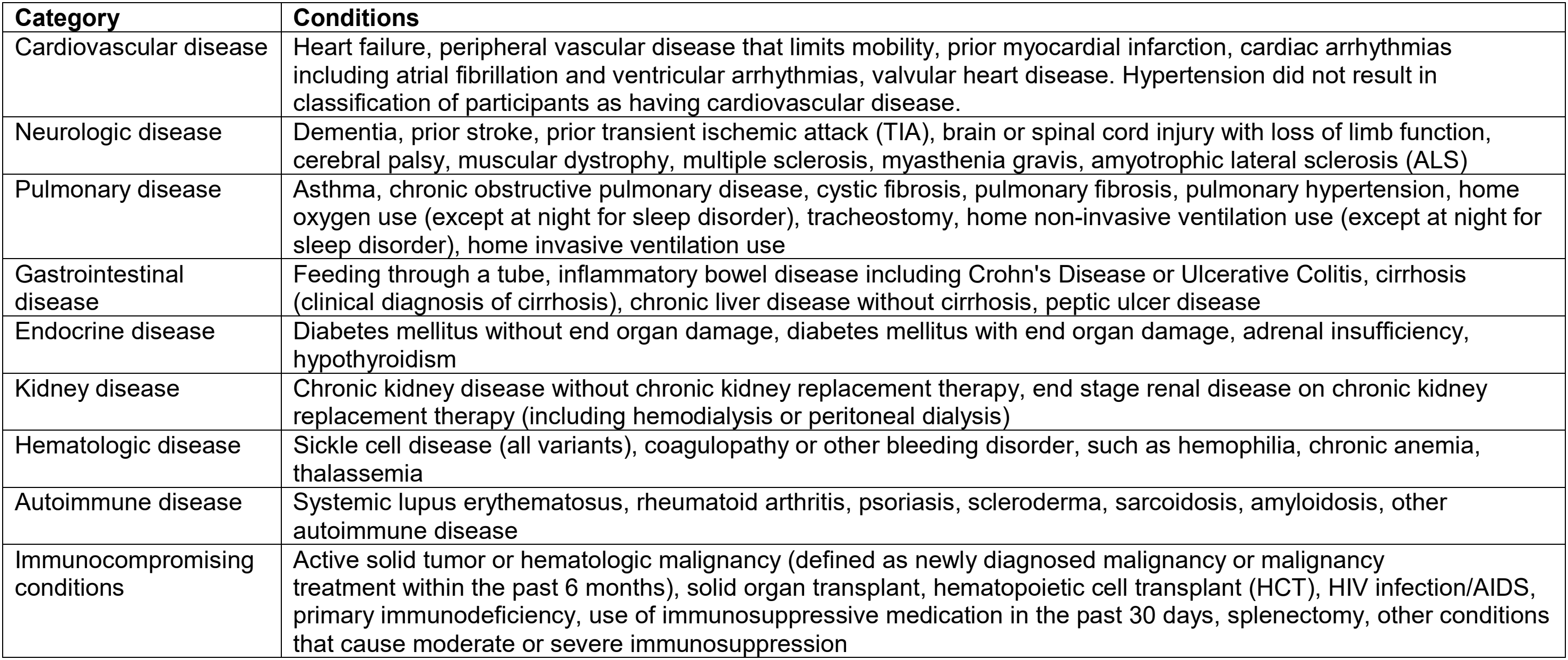
Study comorbidities and immunocompromising conditions.

**Supplemental Table 2.**
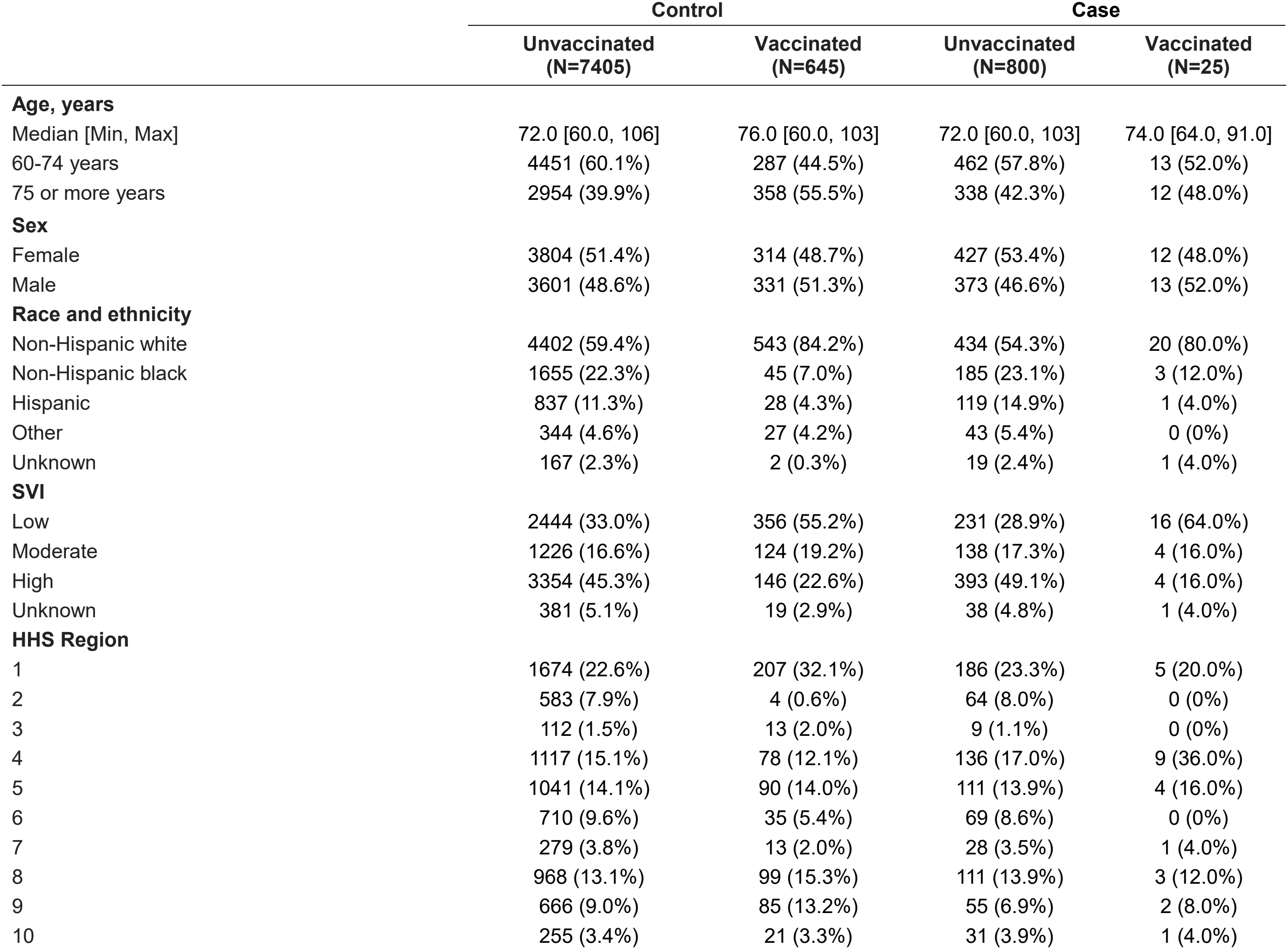
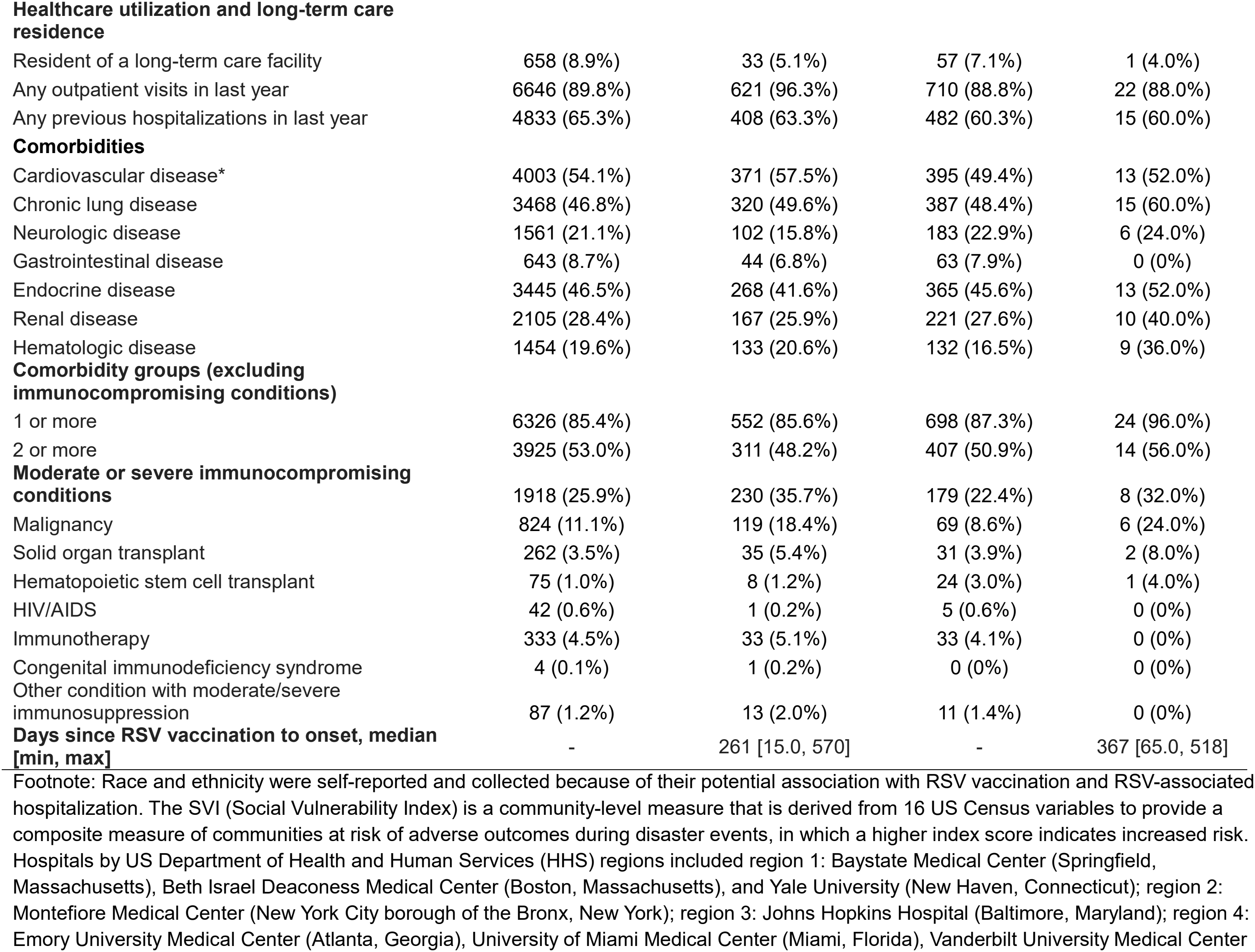
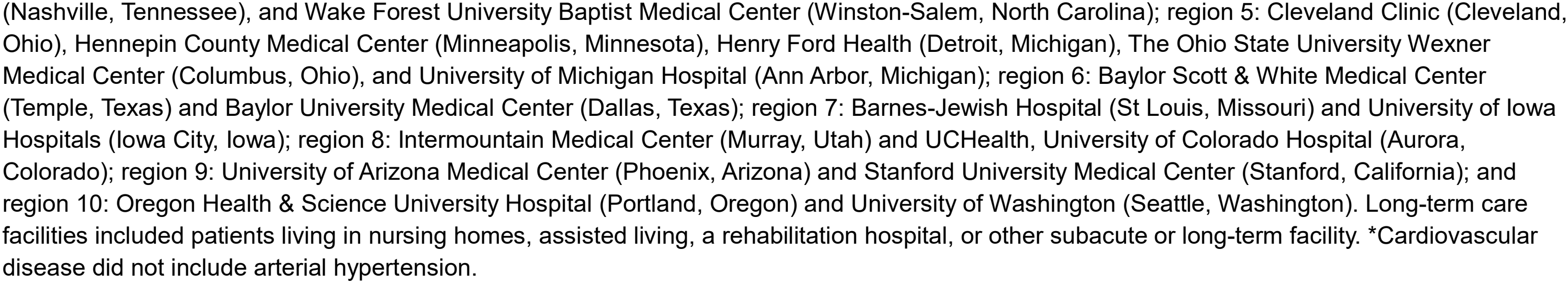
Characteristics of cases and controls by vaccination status for assessment of vaccine effectiveness over two seasons.

**Supplemental Table 3.**
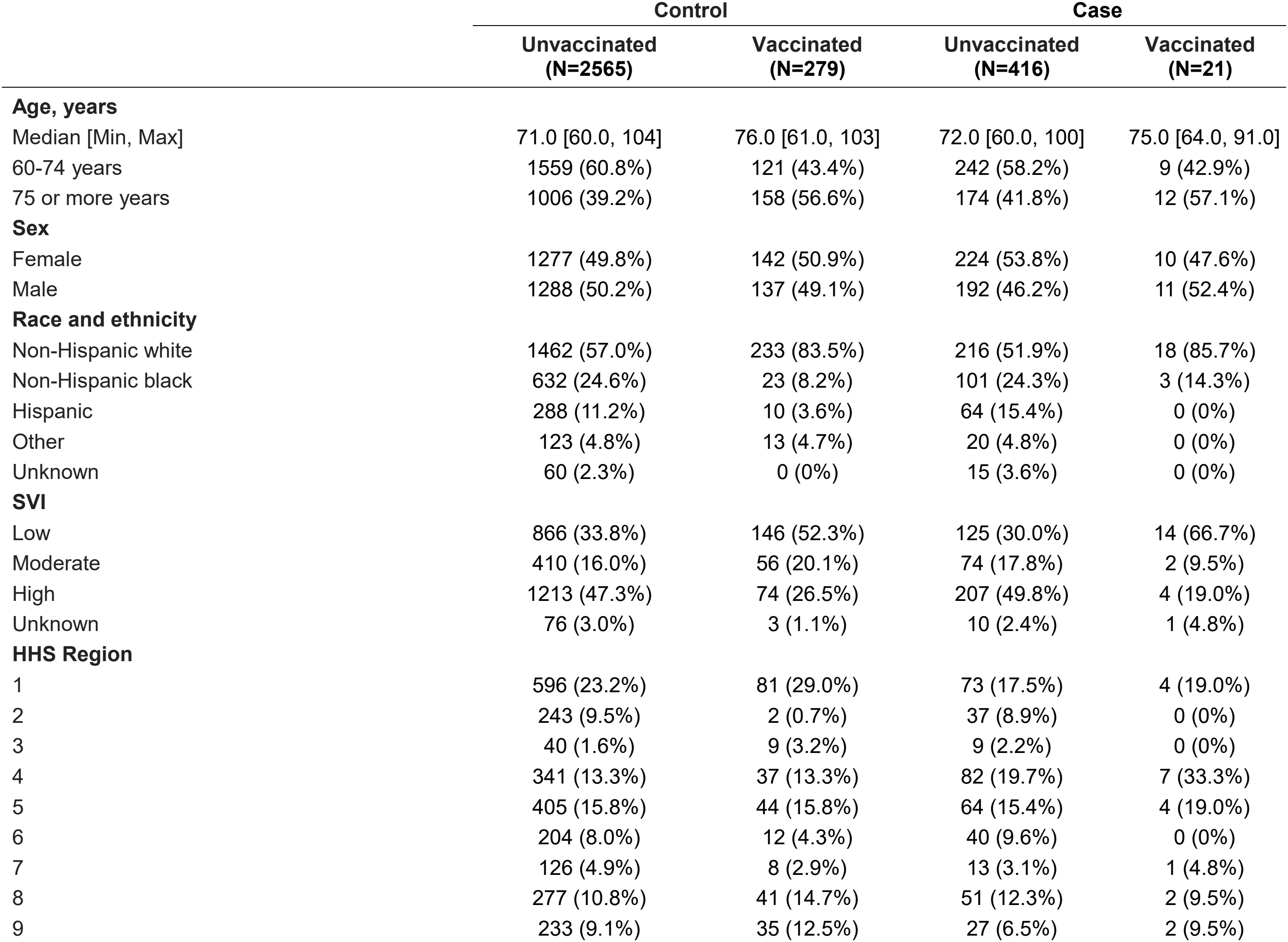
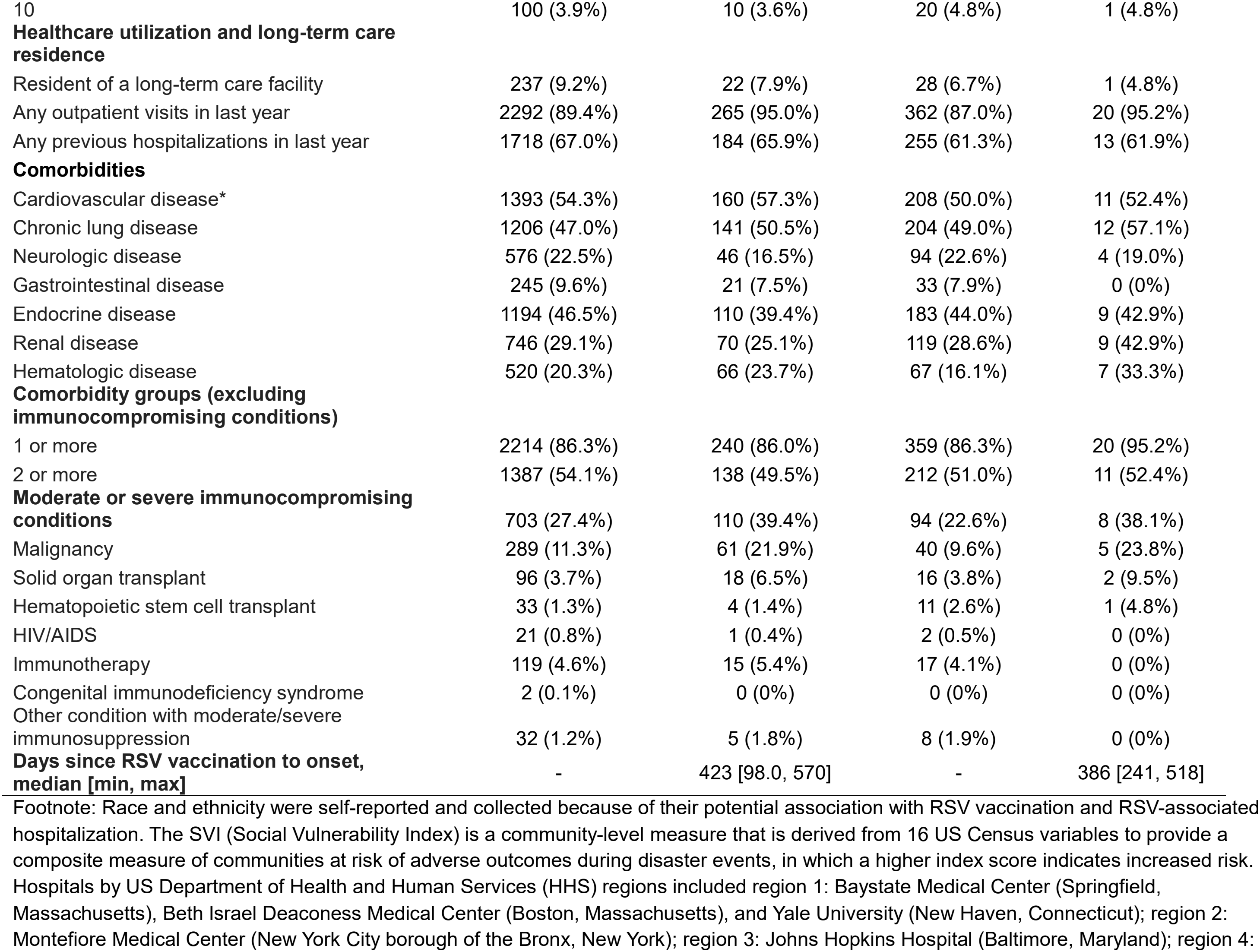
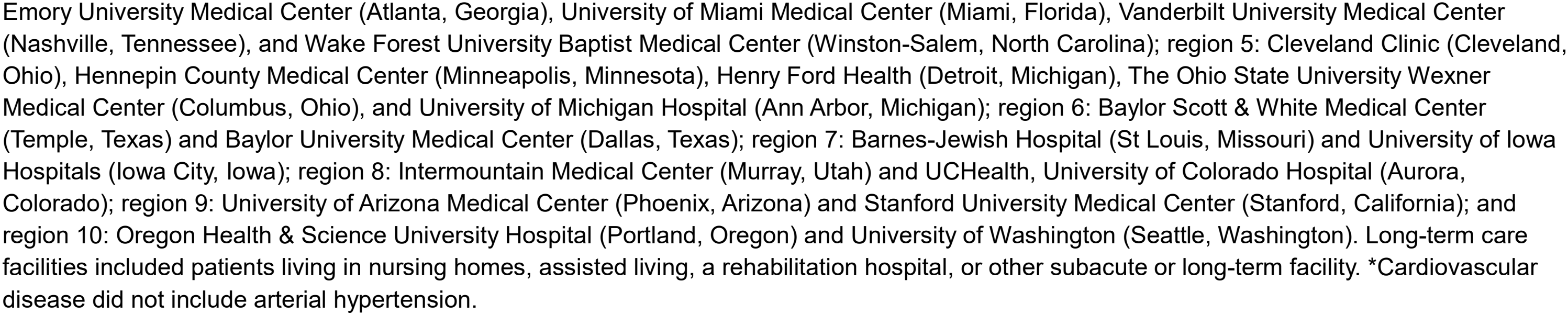
Characteristics of cases and controls by vaccination status for assessment of vaccine effectiveness in second season after vaccination.

