## Supplemental Tables for "Effectiveness of the adjuvanted RSVPreF3 vaccine in preventing RSV-associated hospitalizations among adults age 60 years or older during two consecutive seasons, United States 2023-2025"

Supplemental Table 1. Study comorbidities and immunocompromising conditions

Supplemental Table 2. Characteristics of cases and controls by vaccination status for assessment of vaccine effectiveness over two seasons

Supplemental Table 3. Characteristics of cases and controls by vaccination status for assessment of vaccine effectiveness in second season after vaccination

Supplemental Table 1. Study comorbidities and immunocompromising conditions

| **Category** | **Conditions** |
| --- | --- |
| Cardiovascular disease | Heart failure, peripheral vascular disease that limits mobility, prior myocardial infarction, cardiac arrhythmias including atrial fibrillation and ventricular arrhythmias, valvular heart disease. Hypertension did not result in classification of participants as having cardiovascular disease. |
| Neurologic disease | Dementia, prior stroke, prior transient ischemic attack (TIA), brain or spinal cord injury with loss of limb function, cerebral palsy, muscular dystrophy, multiple sclerosis, myasthenia gravis, amyotrophic lateral sclerosis (ALS) |
| Pulmonary disease | Asthma, chronic obstructive pulmonary disease, cystic fibrosis, pulmonary fibrosis, pulmonary hypertension, home oxygen use (except at night for sleep disorder), tracheostomy, home non-invasive ventilation use (except at night for sleep disorder), home invasive ventilation use |
| Gastrointestinal disease | Feeding through a tube, inflammatory bowel disease including Crohn's Disease or Ulcerative Colitis, cirrhosis (clinical diagnosis of cirrhosis), chronic liver disease without cirrhosis, peptic ulcer disease |
| Endocrine disease | Diabetes mellitus without end organ damage, diabetes mellitus with end organ damage, adrenal insufficiency, hypothyroidism |
| Kidney disease | Chronic kidney disease without chronic kidney replacement therapy, end stage renal disease on chronic kidney replacement therapy (including hemodialysis or peritoneal dialysis) |
| Hematologic disease | Sickle cell disease (all variants), coagulopathy or other bleeding disorder, such as hemophilia, chronic anemia, thalassemia |
| Autoimmune disease | Systemic lupus erythematosus, rheumatoid arthritis, psoriasis, scleroderma, sarcoidosis, amyloidosis, other autoimmune disease |
| Immunocompromising conditions | Active solid tumor or hematologic malignancy (defined as newly diagnosed malignancy or malignancy  treatment within the past 6 months), solid organ transplant, hematopoietic cell transplant (HCT), HIV infection/AIDS, primary immunodeficiency, use of immunosuppressive medication in the past 30 days, splenectomy, other conditions that cause moderate or severe immunosuppression |

Supplemental Table 2. Characteristics of cases and controls by vaccination status for assessment of vaccine effectiveness over two seasons

|  | **Control** | | **Case** | | |
| --- | --- | --- | --- | --- | --- |
|  | **Unvaccinated**  **(N=7405)** | **Vaccinated**  **(N=645)** | | **Unvaccinated**  **(N=800)** | **Vaccinated**  **(N=25)** |
| **Age, years** |  |  | |  |  |
| Median [Min, Max] | 72.0 [60.0, 106] | 76.0 [60.0, 103] | | 72.0 [60.0, 103] | 74.0 [64.0, 91.0] |
| 60-74 years | 4451 (60.1%) | 287 (44.5%) | | 462 (57.8%) | 13 (52.0%) |
| 75 or more years | 2954 (39.9%) | 358 (55.5%) | | 338 (42.3%) | 12 (48.0%) |
| **Sex** |  |  | |  |  |
| Female | 3804 (51.4%) | 314 (48.7%) | | 427 (53.4%) | 12 (48.0%) |
| Male | 3601 (48.6%) | 331 (51.3%) | | 373 (46.6%) | 13 (52.0%) |
| **Race and ethnicity** |  |  | |  |  |
| Non-Hispanic white | 4402 (59.4%) | 543 (84.2%) | | 434 (54.3%) | 20 (80.0%) |
| Non-Hispanic black | 1655 (22.3%) | 45 (7.0%) | | 185 (23.1%) | 3 (12.0%) |
| Hispanic | 837 (11.3%) | 28 (4.3%) | | 119 (14.9%) | 1 (4.0%) |
| Other | 344 (4.6%) | 27 (4.2%) | | 43 (5.4%) | 0 (0%) |
| Unknown | 167 (2.3%) | 2 (0.3%) | | 19 (2.4%) | 1 (4.0%) |
| **SVI** |  |  | |  |  |
| Low | 2444 (33.0%) | 356 (55.2%) | | 231 (28.9%) | 16 (64.0%) |
| Moderate | 1226 (16.6%) | 124 (19.2%) | | 138 (17.3%) | 4 (16.0%) |
| High | 3354 (45.3%) | 146 (22.6%) | | 393 (49.1%) | 4 (16.0%) |
| Unknown | 381 (5.1%) | 19 (2.9%) | | 38 (4.8%) | 1 (4.0%) |
| **HHS Region** |  |  | |  |  |
| 1 | 1674 (22.6%) | 207 (32.1%) | | 186 (23.3%) | 5 (20.0%) |
| 2 | 583 (7.9%) | 4 (0.6%) | | 64 (8.0%) | 0 (0%) |
| 3 | 112 (1.5%) | 13 (2.0%) | | 9 (1.1%) | 0 (0%) |
| 4 | 1117 (15.1%) | 78 (12.1%) | | 136 (17.0%) | 9 (36.0%) |
| 5 | 1041 (14.1%) | 90 (14.0%) | | 111 (13.9%) | 4 (16.0%) |
| 6 | 710 (9.6%) | 35 (5.4%) | | 69 (8.6%) | 0 (0%) |
| 7 | 279 (3.8%) | 13 (2.0%) | | 28 (3.5%) | 1 (4.0%) |
| 8 | 968 (13.1%) | 99 (15.3%) | | 111 (13.9%) | 3 (12.0%) |
| 9 | 666 (9.0%) | 85 (13.2%) | | 55 (6.9%) | 2 (8.0%) |
| 10 | 255 (3.4%) | 21 (3.3%) | | 31 (3.9%) | 1 (4.0%) |
| **Healthcare utilization and long-term care residence** |  |  | |  |  |
| Resident of a long-term care facility | 658 (8.9%) | 33 (5.1%) | | 57 (7.1%) | 1 (4.0%) |
| Any outpatient visits in last year | 6646 (89.8%) | 621 (96.3%) | | 710 (88.8%) | 22 (88.0%) |
| Any previous hospitalizations in last year | 4833 (65.3%) | 408 (63.3%) | | 482 (60.3%) | 15 (60.0%) |
| **Comorbidities** |  |  | |  |  |
| Cardiovascular disease* | 4003 (54.1%) | 371 (57.5%) | | 395 (49.4%) | 13 (52.0%) |
| Chronic lung disease | 3468 (46.8%) | 320 (49.6%) | | 387 (48.4%) | 15 (60.0%) |
| Neurologic disease | 1561 (21.1%) | 102 (15.8%) | | 183 (22.9%) | 6 (24.0%) |
| Gastrointestinal disease | 643 (8.7%) | 44 (6.8%) | | 63 (7.9%) | 0 (0%) |
| Endocrine disease | 3445 (46.5%) | 268 (41.6%) | | 365 (45.6%) | 13 (52.0%) |
| Renal disease | 2105 (28.4%) | 167 (25.9%) | | 221 (27.6%) | 10 (40.0%) |
| Hematologic disease | 1454 (19.6%) | 133 (20.6%) | | 132 (16.5%) | 9 (36.0%) |
| **Comorbidity groups (excluding immunocompromising conditions)** |  |  | |  |  |
| 1 or more | 6326 (85.4%) | 552 (85.6%) | | 698 (87.3%) | 24 (96.0%) |
| 2 or more | 3925 (53.0%) | 311 (48.2%) | | 407 (50.9%) | 14 (56.0%) |
| **Moderate or severe immunocompromising conditions** | 1918 (25.9%) | 230 (35.7%) | | 179 (22.4%) | 8 (32.0%) |
| Malignancy | 824 (11.1%) | 119 (18.4%) | | 69 (8.6%) | 6 (24.0%) |
| Solid organ transplant | 262 (3.5%) | 35 (5.4%) | | 31 (3.9%) | 2 (8.0%) |
| Hematopoietic stem cell transplant | 75 (1.0%) | 8 (1.2%) | | 24 (3.0%) | 1 (4.0%) |
| HIV/AIDS | 42 (0.6%) | 1 (0.2%) | | 5 (0.6%) | 0 (0%) |
| Immunotherapy | 333 (4.5%) | 33 (5.1%) | | 33 (4.1%) | 0 (0%) |
| Congenital immunodeficiency syndrome | 4 (0.1%) | 1 (0.2%) | | 0 (0%) | 0 (0%) |
| Other condition with moderate/severe immunosuppression | 87 (1.2%) | 13 (2.0%) | | 11 (1.4%) | 0 (0%) |
| **Days since RSV vaccination to onset, median [min, max]** | - | 261 [15.0, 570] | | - | 367 [65.0, 518] |

Footnote: Race and ethnicity were self-reported and collected because of their potential association with RSV vaccination and RSV-associated hospitalization. The SVI (Social Vulnerability Index) is a community-level measure that is derived from 16 US Census variables to provide a composite measure of communities at risk of adverse outcomes during disaster events, in which a higher index score indicates increased risk. Hospitals by US Department of Health and Human Services (HHS) regions included region 1: Baystate Medical Center (Springfield, Massachusetts), Beth Israel Deaconess Medical Center (Boston, Massachusetts), and Yale University (New Haven, Connecticut); region 2: Montefiore Medical Center (New York City borough of the Bronx, New York); region 3: Johns Hopkins Hospital (Baltimore, Maryland); region 4: Emory University Medical Center (Atlanta, Georgia), University of Miami Medical Center (Miami, Florida), Vanderbilt University Medical Center (Nashville, Tennessee), and Wake Forest University Baptist Medical Center (Winston-Salem, North Carolina); region 5: Cleveland Clinic (Cleveland, Ohio), Hennepin County Medical Center (Minneapolis, Minnesota), Henry Ford Health (Detroit, Michigan), The Ohio State University Wexner Medical Center (Columbus, Ohio), and University of Michigan Hospital (Ann Arbor, Michigan); region 6: Baylor Scott & White Medical Center (Temple, Texas) and Baylor University Medical Center (Dallas, Texas); region 7: Barnes-Jewish Hospital (St Louis, Missouri) and University of Iowa Hospitals (Iowa City, Iowa); region 8: Intermountain Medical Center (Murray, Utah) and UCHealth, University of Colorado Hospital (Aurora, Colorado); region 9: University of Arizona Medical Center (Phoenix, Arizona) and Stanford University Medical Center (Stanford, California); and region 10: Oregon Health & Science University Hospital (Portland, Oregon) and University of Washington (Seattle, Washington). Long-term care facilities included patients living in nursing homes, assisted living, a rehabilitation hospital, or other subacute or long-term facility. *Cardiovascular disease did not include arterial hypertension.

Supplemental Table 3. Characteristics of cases and controls by vaccination status for assessment of vaccine effectiveness in second season after vaccination

|  | **Control** | | **Case** | |
| --- | --- | --- | --- | --- |
|  | **Unvaccinated**  **(N=2565)** | **Vaccinated**  **(N=279)** | **Unvaccinated**  **(N=416)** | **Vaccinated**  **(N=21)** |
| **Age, years** |  |  |  |  |
| Median [Min, Max] | 71.0 [60.0, 104] | 76.0 [61.0, 103] | 72.0 [60.0, 100] | 75.0 [64.0, 91.0] |
| 60-74 years | 1559 (60.8%) | 121 (43.4%) | 242 (58.2%) | 9 (42.9%) |
| 75 or more years | 1006 (39.2%) | 158 (56.6%) | 174 (41.8%) | 12 (57.1%) |
| **Sex** |  |  |  |  |
| Female | 1277 (49.8%) | 142 (50.9%) | 224 (53.8%) | 10 (47.6%) |
| Male | 1288 (50.2%) | 137 (49.1%) | 192 (46.2%) | 11 (52.4%) |
| **Race and ethnicity** |  |  |  |  |
| Non-Hispanic white | 1462 (57.0%) | 233 (83.5%) | 216 (51.9%) | 18 (85.7%) |
| Non-Hispanic black | 632 (24.6%) | 23 (8.2%) | 101 (24.3%) | 3 (14.3%) |
| Hispanic | 288 (11.2%) | 10 (3.6%) | 64 (15.4%) | 0 (0%) |
| Other | 123 (4.8%) | 13 (4.7%) | 20 (4.8%) | 0 (0%) |
| Unknown | 60 (2.3%) | 0 (0%) | 15 (3.6%) | 0 (0%) |
| **SVI** |  |  |  |  |
| Low | 866 (33.8%) | 146 (52.3%) | 125 (30.0%) | 14 (66.7%) |
| Moderate | 410 (16.0%) | 56 (20.1%) | 74 (17.8%) | 2 (9.5%) |
| High | 1213 (47.3%) | 74 (26.5%) | 207 (49.8%) | 4 (19.0%) |
| Unknown | 76 (3.0%) | 3 (1.1%) | 10 (2.4%) | 1 (4.8%) |
| **HHS Region** |  |  |  |  |
| 1 | 596 (23.2%) | 81 (29.0%) | 73 (17.5%) | 4 (19.0%) |
| 2 | 243 (9.5%) | 2 (0.7%) | 37 (8.9%) | 0 (0%) |
| 3 | 40 (1.6%) | 9 (3.2%) | 9 (2.2%) | 0 (0%) |
| 4 | 341 (13.3%) | 37 (13.3%) | 82 (19.7%) | 7 (33.3%) |
| 5 | 405 (15.8%) | 44 (15.8%) | 64 (15.4%) | 4 (19.0%) |
| 6 | 204 (8.0%) | 12 (4.3%) | 40 (9.6%) | 0 (0%) |
| 7 | 126 (4.9%) | 8 (2.9%) | 13 (3.1%) | 1 (4.8%) |
| 8 | 277 (10.8%) | 41 (14.7%) | 51 (12.3%) | 2 (9.5%) |
| 9 | 233 (9.1%) | 35 (12.5%) | 27 (6.5%) | 2 (9.5%) |
| 10 | 100 (3.9%) | 10 (3.6%) | 20 (4.8%) | 1 (4.8%) |
| **Healthcare utilization and long-term care residence** |  |  |  |  |
| Resident of a long-term care facility | 237 (9.2%) | 22 (7.9%) | 28 (6.7%) | 1 (4.8%) |
| Any outpatient visits in last year | 2292 (89.4%) | 265 (95.0%) | 362 (87.0%) | 20 (95.2%) |
| Any previous hospitalizations in last year | 1718 (67.0%) | 184 (65.9%) | 255 (61.3%) | 13 (61.9%) |
| **Comorbidities** |  |  |  |  |
| Cardiovascular disease* | 1393 (54.3%) | 160 (57.3%) | 208 (50.0%) | 11 (52.4%) |
| Chronic lung disease | 1206 (47.0%) | 141 (50.5%) | 204 (49.0%) | 12 (57.1%) |
| Neurologic disease | 576 (22.5%) | 46 (16.5%) | 94 (22.6%) | 4 (19.0%) |
| Gastrointestinal disease | 245 (9.6%) | 21 (7.5%) | 33 (7.9%) | 0 (0%) |
| Endocrine disease | 1194 (46.5%) | 110 (39.4%) | 183 (44.0%) | 9 (42.9%) |
| Renal disease | 746 (29.1%) | 70 (25.1%) | 119 (28.6%) | 9 (42.9%) |
| Hematologic disease | 520 (20.3%) | 66 (23.7%) | 67 (16.1%) | 7 (33.3%) |
| **Comorbidity groups (excluding immunocompromising conditions)** |  |  |  |  |
| 1 or more | 2214 (86.3%) | 240 (86.0%) | 359 (86.3%) | 20 (95.2%) |
| 2 or more | 1387 (54.1%) | 138 (49.5%) | 212 (51.0%) | 11 (52.4%) |
| **Moderate or severe immunocompromising conditions** | 703 (27.4%) | 110 (39.4%) | 94 (22.6%) | 8 (38.1%) |
| Malignancy | 289 (11.3%) | 61 (21.9%) | 40 (9.6%) | 5 (23.8%) |
| Solid organ transplant | 96 (3.7%) | 18 (6.5%) | 16 (3.8%) | 2 (9.5%) |
| Hematopoietic stem cell transplant | 33 (1.3%) | 4 (1.4%) | 11 (2.6%) | 1 (4.8%) |
| HIV/AIDS | 21 (0.8%) | 1 (0.4%) | 2 (0.5%) | 0 (0%) |
| Immunotherapy | 119 (4.6%) | 15 (5.4%) | 17 (4.1%) | 0 (0%) |
| Congenital immunodeficiency syndrome | 2 (0.1%) | 0 (0%) | 0 (0%) | 0 (0%) |
| Other condition with moderate/severe immunosuppression | 32 (1.2%) | 5 (1.8%) | 8 (1.9%) | 0 (0%) |
| **Days since RSV vaccination to onset, median [min, max]** | - | 423 [98.0, 570] | - | 386 [241, 518] |

Footnote: Race and ethnicity were self-reported and collected because of their potential association with RSV vaccination and RSV-associated hospitalization. The SVI (Social Vulnerability Index) is a community-level measure that is derived from 16 US Census variables to provide a composite measure of communities at risk of adverse outcomes during disaster events, in which a higher index score indicates increased risk. Hospitals by US Department of Health and Human Services (HHS) regions included region 1: Baystate Medical Center (Springfield, Massachusetts), Beth Israel Deaconess Medical Center (Boston, Massachusetts), and Yale University (New Haven, Connecticut); region 2: Montefiore Medical Center (New York City borough of the Bronx, New York); region 3: Johns Hopkins Hospital (Baltimore, Maryland); region 4: Emory University Medical Center (Atlanta, Georgia), University of Miami Medical Center (Miami, Florida), Vanderbilt University Medical Center (Nashville, Tennessee), and Wake Forest University Baptist Medical Center (Winston-Salem, North Carolina); region 5: Cleveland Clinic (Cleveland, Ohio), Hennepin County Medical Center (Minneapolis, Minnesota), Henry Ford Health (Detroit, Michigan), The Ohio State University Wexner Medical Center (Columbus, Ohio), and University of Michigan Hospital (Ann Arbor, Michigan); region 6: Baylor Scott & White Medical Center (Temple, Texas) and Baylor University Medical Center (Dallas, Texas); region 7: Barnes-Jewish Hospital (St Louis, Missouri) and University of Iowa Hospitals (Iowa City, Iowa); region 8: Intermountain Medical Center (Murray, Utah) and UCHealth, University of Colorado Hospital (Aurora, Colorado); region 9: University of Arizona Medical Center (Phoenix, Arizona) and Stanford University Medical Center (Stanford, California); and region 10: Oregon Health & Science University Hospital (Portland, Oregon) and University of Washington (Seattle, Washington). Long-term care facilities included patients living in nursing homes, assisted living, a rehabilitation hospital, or other subacute or long-term facility. *Cardiovascular disease did not include arterial hypertension.
